# Effects of Janda’s Approach Versus Instrument Assisted Soft Tissue Mobilization on Pain, Fatigue and Posture among Individuals with Upper Cross Syndrome: Randomised Clinical Trial

**DOI:** 10.64898/2026.12.29.26371549

**Authors:** Sadia Sabir, Malika Azhar Sultan, Kainat Zikria, Khizra Hamid

## Abstract

**Background:** Upper Crossed Syndrome is characterized by imbalance between overactive and underactive muscle groups on anterior and posterior sides of upper body. Sedentary behavior and poor sitting are key contributors to muscle imbalance. It disturbs posture, limit movement, and contribute to pain, fatigue, and functional limitations. Janda’s approach includes static stretching, isometric contraction, and sensorimotor training. Instrument-Assisted Soft Tissue Mobilization is manual technique intended to break soft tissue adhesions. Hot pack and TENS were provided to both groups as routine PT. Although many studies have evaluated treatment of UCS, limited literature compared Janda’s Approach and IASTM, particularly for fatigue. Therefore, this study compared Janda’s Approach and IASTM effects on pain, fatigue, and posture among individuals with UCS.

**Objective:** To evaluate Effectiveness of Janda’s Approach Versus Instrument Assisted Soft Tissue Mobilization on Pain, Fatigue and Posture among Individuals with Upper Cross Syndrome.

**Methods:** This double blinded randomized clinical trial was registered at ClinicalTrials.gov (NCT07372391), 72 participants having UCS were recruited from MD Health Center, of whom 68 participants were randomized to Janda’s approach and IASTM groups using computer generated randomization sequence in SPSS. Each group received intervention for 6 weeks. Pain, fatigue and posture were assessed at 3 and 6 weeks. SPSS version 26 was utilized to analyze data.

**Results:** Out of 68 participants 60 completed study. At 6 weeks, pain, fatigue and postural misalignment decreased significantly more in Janda group than IASTM.

**Conclusion:** Both techniques were effective in improving outcomes in individuals with UCS. However, Janda’s approach produced better overall improvement.

**KEY MESSAGES:** *What is already known on this topic:* UCS is a muscular imbalance characterized by tightness and weakness of anterior and posterior muscles of upper body. Therapeutic exercises, postural interventions and soft tissue techniques are used to treat this syndrome. Evidence comparing Janda’s Approach with IASTM for UCS is limited; furthermore, fatigue element was also neglected.

*What this study adds:* This Study directly compared Janda’s approach with IASTM and also measured fatigue as an outcome. This study showed that both interventions were associated with improvement in pain, fatigue and posture, but this trial found greater improvement in Janda group at 6 weeks.

*How this study might affect research, practice or policy:* Janda’s Approach may be considered as a rehabilitation approach for individuals with UCS. The findings of this study may help physiotherapists when selecting interventions targeting pain, fatigue and postural alignment.

## INTRODUCTION

Upper cross syndrome (UCS) is a postural disorder that commonly affects neck, shoulders, and upper back regions. It develops because of an imbalance between overactive and underactive muscle groups on the anterior and posterior sides of upper body, with a reported prevalence of up to 60% in certain populations^1^. The shortened anterior muscles are counterbalanced by shortening of the posterior muscles, in the same manner; weakened anterior muscles are counterbalanced with weakness of posterior muscles, producing the typical crossed syndrome identified by Vladimir Janda^1^. Poor sitting posture, unhealthy lifestyle habits, prolonged sedentary behavior, obesity, excessive reliance on machines in daily activities, working with flexed posture for long hours, lifting loads in incorrect posture, poorly designed work furniture, and limited or absent physical activity during leisure time are key contributors to altered biomechanical alignment of multiple joints that is a main risk factor for muscle imbalance^2^. Fatigue, typically a result of prolonged static posture-induced strain and muscle imbalance, is usually unaddressed but prevalent in UCS patients. Scapular muscles alteration in UCS not only disrupts the scapular movements, but cervical and shoulder muscles stabilization and motion is also influenced. Further progression of muscle imbalance results in more joint damage and modified movement patterns causing further dysfunction^1^.

UCS can be managed with multiple interventions including stretching, strengthening, stabilization exercises of scapula and neck, modified exercises, muscle energy techniques (MET), interferential current therapy, McKenzie exercises, relaxation exercises, pressure biofeedback, hydrotherapy, corrective exercise program (CEP)^3^.

In 1979, Vladimir Janda identified crossed syndromes, and established a rehabilitation program, which he titled after himself as “Janda’s approach”. It specifically targets muscle imbalance and it includes combination of static stretching, isometric contraction exercises and sensorimotor training. Kim et al. in their study concluded that MSK related symptoms were significantly reduced in Janda based stretching program than in static stretching program. To execute Janda’s approach it follows a sequence; stretching of tight muscles must be performed before strengthening the weak ones. He also reported that strengthening is a key regulator that restores normal muscle tendon length and maintains the correct posture while stretching improves tissue extensibility and mobility which ultimately reduces pain and fatigue^4^. Stretching component when applied not only lengthen the tight muscles, but also reduce their control in abnormal movement patterns. Correspondingly, strengthening exercises also aims at reawakening underactive muscles that are unable to activate during ADL’s. Furthermore, sensorimotor training restores motor system function through motor re-learning. This balanced approach is significantly effective for postural imbalances like UCS. By restoring these muscle imbalances, it promotes optimized and controlled movement, reducing associated pain and postural dysfunctions^5^.

Instrument assisted soft-tissue mobilization (IASTM) is a manual therapy technique that is based on cross friction massage concept developed by James Cyriax. It is a type of myofascial release that is applied through manual strokes with the help of an instrument that is made of stainless steel material with beveled edges that conforms the anatomical contours of the body in order to manipulate the myofascial tissues^6^. It is also known as Graston technique, a manual technique intended to efficiently break soft tissue adhesions and atypical cross-linkages within fascia and muscle tissue. By the application of this tool, the healing process increases and results in early phase recovery as well^7^.

In addition to Janda’s approach and IASTM; hot pack and transcutaneous electrical nerve stimulation (TENS) were provided to both groups as routine physical therapy, because they are universally validated for their supplementary function in alleviating MSK conditions like Upper Cross Syndrome. These modalities are commonly used as adjuncts in physical therapy due to their effectiveness in relieving discomfort and preparing tissues for further therapeutic interventions. By incorporating hot pack and TENS in both groups, the study assures a standardized base treatment, allowing a more accurate comparison of the specific effects of each specialized intervention^8^.

Despite many studies have been published on treatment of upper cross syndrome, but there is limited literature available on comparison of Janda’s approach and instrument-assisted soft tissue mobilization (IASTM). Also, the fatigue element, which is one of the vital symptoms that develops as a result of sustained muscle imbalances was least considered in the treatment of UCS. This leads to a gap in evidence to direct clinicians in selecting the most effective treatment approach. The main focus of this study was to address these gaps by comparing the effectiveness of Janda’s approach and IASTM on pain, fatigue, and posture among individuals with UCS. The findings of this study will help clinicians in selecting an appropriate treatment strategy for the management of UCS. The alternative hypothesis was that Janda’s approach and IASTM would differ significantly in reducing pain and fatigue and improving posture in individuals with UCS.

## METHODOLOGY

### Study Design and Setting

This study was a two-arm, parallel-group, superiority randomized clinical trial with a 1:1 allocation ratio conducted at MD Health Center, Lahore, Pakistan, from August 2025 to February 2026 after obtaining approval from the Institutional Review Board (IRB) Department of Physical Therapy, FORS Lahore (Approval No. DPT/ERB/36; Approval date: 19/08/2025). The trial was retrospectively registered at ClinicalTrials.gov (NCT07372391; https://clinicaltrials.gov/study/NCT07372391) on January 20, 2026. The trial was completed as planned, with no early stopping or termination of the study. Written informed consent was obtained from all participants. Participants were recruited using a non-probability convenience sampling technique.

### Changes to Trial Protocol

The original research protocol specified outcome assessments at baseline, week 2, and week 4. Following consultation with the supervisor, the assessment time points were revised to baseline, week 3, and week 6 to allow sufficient time for clinically meaningful postural changes to occur.

### Patient and Public involvement

Patients and the public were not involved in the design, conduct, reporting or dissemination plans of this trial.

### Sample Size Calculation

The sample size of 72 participants (36 in each group) was calculated using OpenEpi version 3.01 with a 95% confidence interval and 80% power based on the pain outcome reported by Sasun et al.^9^, An additional 20% attrition rate was considered during sample size estimation. The sample size calculation is presented in *supplementary file 3 as figure 2*.

### Eligibility Criteria

Individuals aged 19–44 years of either gender with upper crossed syndrome, characterized by tightness of the pectoralis major and upper trapezius along with weakness of the serratus anterior and lower trapezius, forward head posture for at least three months, neck, upper back or shoulder pain with a Numeric Pain Rating Scale (NPRS) score of ≥5, and a Fatigue Severity Scale (FSS) score of ≥4 were included^7, 10–13^. Participants with congenital malformations, thoracic outlet syndrome, inflammatory or infectious conditions, migraine- or disc-related headaches, cervical or spinal malignancies, or fractures involving the shoulder, scapula, cervical spine, or clavicle were excluded^14^.

### Randomization, Allocation and Blinding

Participants were randomly allocated to either the Janda’s Approach group or the Instrument-Assisted Soft Tissue Mobilization (IASTM) group using a computer-generated simple randomization sequence created by the supervisor in SPSS, with a 1:1 allocation ratio and without stratification or blocking. Participants who met the eligibility criteria and provided written informed consent were enrolled by the primary researcher. Allocation concealment was ensured through sequentially numbered, opaque, sealed envelopes. The personnel responsible for participant enrolment and intervention assignment had no access to the random allocation sequence before the sealed envelopes were opened. After enrolment, the next envelope in sequence was opened by the primary researcher, and the participant was allocated to either the Janda’s Approach group or the IASTM group according to the enclosed allocation. The study followed a double-blind design, where both the participants and the outcome assessor remained unaware of group allocation. The outcome assessor was blinded to group allocation and was not involved in treatment delivery. Participants were informed that two active physiotherapy interventions were being compared but were not informed of the study hypothesis regarding which intervention was expected to produce greater improvement.

### Interventions

#### Routine Physiotherapy

Both groups received routine physiotherapy before targeted intervention, consisting of 15 minutes of hot pack application and transcutaneous electrical nerve stimulation (TENS), 3 sessions per week for 6 weeks. Application of heat was done using an electrical hot pack superficially on the upper back region with participant in prone position. The hot pack was wrapped properly in two layers of towel to ensure safe heat transfer, in terms of promoting local circulation and improving muscular tension. Following that, TENS was applied, stick on surface electrodes were bilaterally positioned over upper trapezius muscles and electrical stimulation was applied^15^.

#### Janda’s Approach

Janda’s Approach group received a structured program including stretching for upper trapezius and pectoralis major, while serratus anterior and lower trapezius was isometrically strengthened. Static stretching consisted of at least 15-second holds, performed in seated position for the upper trapezius (neck lateral flexion stretch) and pectoralis major (hands-behind-neck stretch). Isometric training was conducted under the guidance of certified expert, with participants performing 3 maximal voluntary contractions held for 3 seconds each for serratus anterior (wall push up plus isometric hold) and for lower trapezius (prone shoulder extension hold). Sensorimotor training includes following tasks chin tuck ins, scapular setting, wall alignment drills, diagonal arm patterns to enhance proprioception. Finally, controlled arm swings and neck nodding were performed to promote muscle relaxation and recovery^16^. Each treatment session lasted approximately 45 minutes for 6 weeks, including 15 minutes of routine PT and 30 minutes of group-specific intervention (Janda’s Approach).

#### Instrument Assisted Soft Tissue Mobilization

The IASTM group received application of emollient gel for lubrication and IASTM using the Graston tool, on upper trapezius and pectoralis major. It was applied to the pectoralis major (in supine lying) and upper trapezius (in sitting) using sweeping strokes with the instrument held at approximately a 30°–60° angle to the skin, following the direction of muscle fibers to address soft tissue restrictions. Pressure was maintained at a moderate level (as tolerated by patient) to induce a therapeutic stretch without excessive discomfort, though mild erythema was occasionally observed. After relaxing the tight muscles, weak muscles (serratus anterior and lower trapezius) were strengthened through isometric strengthening. At last, icing was done to minimize post-treatment soreness and inflammation^7, 17^. Each treatment session lasted approximately 45 minutes for 6 weeks, comprising 15 minutes of routine PT and 30 minutes of group-specific intervention (IASTM).

Detailed intervention protocols according to the FITT principle are provided in *supplementary file 4 as tables S1–S3*.

### Outcome Measures

The primary outcomes of this study were pain intensity, fatigue, and posture. Pain intensity was assessed using the Numeric Pain Rating Scale (NPRS), fatigue was assessed using the Fatigue Severity Scale (FSS), and posture was assessed using the REEDCO Posture Assessment Scale (RPS). All outcomes were assessed at baseline, after three weeks, and at the end of six weeks. Outcome scores were summarized as mean ± standard deviation or median and interquartile range, as appropriate, and compared within and between groups.

#### Pain

Pain intensity was assessed using the Numeric Pain Rating Scale (NPRS), an 11-point scale ranging from 0 (no pain) to 10 (worst imaginable pain). The NPRS is a valid and reliable instrument for measuring pain in individuals with musculoskeletal disorders^18^.

#### Fatigue

Fatigue was measured using the Fatigue Severity Scale (FSS), a nine-item questionnaire scored on a 7-point Likert scale. The FSS has demonstrated excellent validity and reliability in clinical populations^19^.

#### Posture

Posture was assessed using the REEDCO Posture Assessment Scale, an observational tool used to evaluate postural alignment. The scale has shown good validity and reliability^20, 21^. Outcome measurements were recorded at baseline, after three weeks, and at the end of six weeks.

### Statistical Analysis

SPSS version 26 was utilized to carry out statistical analysis. Descriptive statistics were calculated for demographic variables and continuous data. Descriptive statistics as well as baseline characteristics were shown as Mean±SD (standard deviation). After this, inferential statistics were performed, in which Shapiro-Wilk test was used to assess the normality of outcome measures. A p-value <0.05 was considered statistically significant. Shapiro-Wilk test revealed that pre-intervention NPRS as well as pre-intervention REEDCO scores both were not normally distributed (p<0.05) while pre-intervention FSS scores were normally distributed (p>0.05). Detailed results of normality testing are presented in *supplementary file 4 as table S4.* For inferential statistics, Mann–Whitney U test was used for between-group comparisons of NPRS and REEDCO (non-normally distributed variables) while an Independent Samples t-test was used for between-group comparison of FSS (normally distributed variable). Friedman test was used for within-group comparisons of NPRS and REEDCO whereas Repeated Measures ANOVA test was applied for FSS. The analysis included the 60 participants who completed the trial, with 30 analyzed in each group according to their original allocation. Participants with incomplete outcome data were excluded from the analysis. No missing data were imputed.

### Adverse Events

Mild erythema was occasionally observed at the treatment site following IASTM. Adverse events were not systematically quantified during the study.

## RESULTS

### Participant’s Flow and Recruitment

Participant flow throughout the study is presented in Figure 1. A total of 72 participants were assessed for eligibility, of whom 4 declined to participate and 68 were randomized into two groups. Thirty-four participants were allocated to Janda’s Approach group, of whom 33 received the allocated intervention, while 34 were allocated to the IASTM group, of whom 32 received the allocated intervention. One participant in Janda’s Approach group did not receive the allocated intervention due to residence in a distant area, while two participants in the IASTM group refused the allocated treatment. During follow-up, three participants in Janda’s Approach group were lost to follow-up due to inflexible working hours, while two participants in the IASTM group were lost to follow-up due to concerns regarding post-treatment side effects. Consequently, 30 participants from each group completed the study and were included in the per-protocol analysis, resulting in a total of 60 participants analyzed for the primary outcomes.

**Figure 1.**
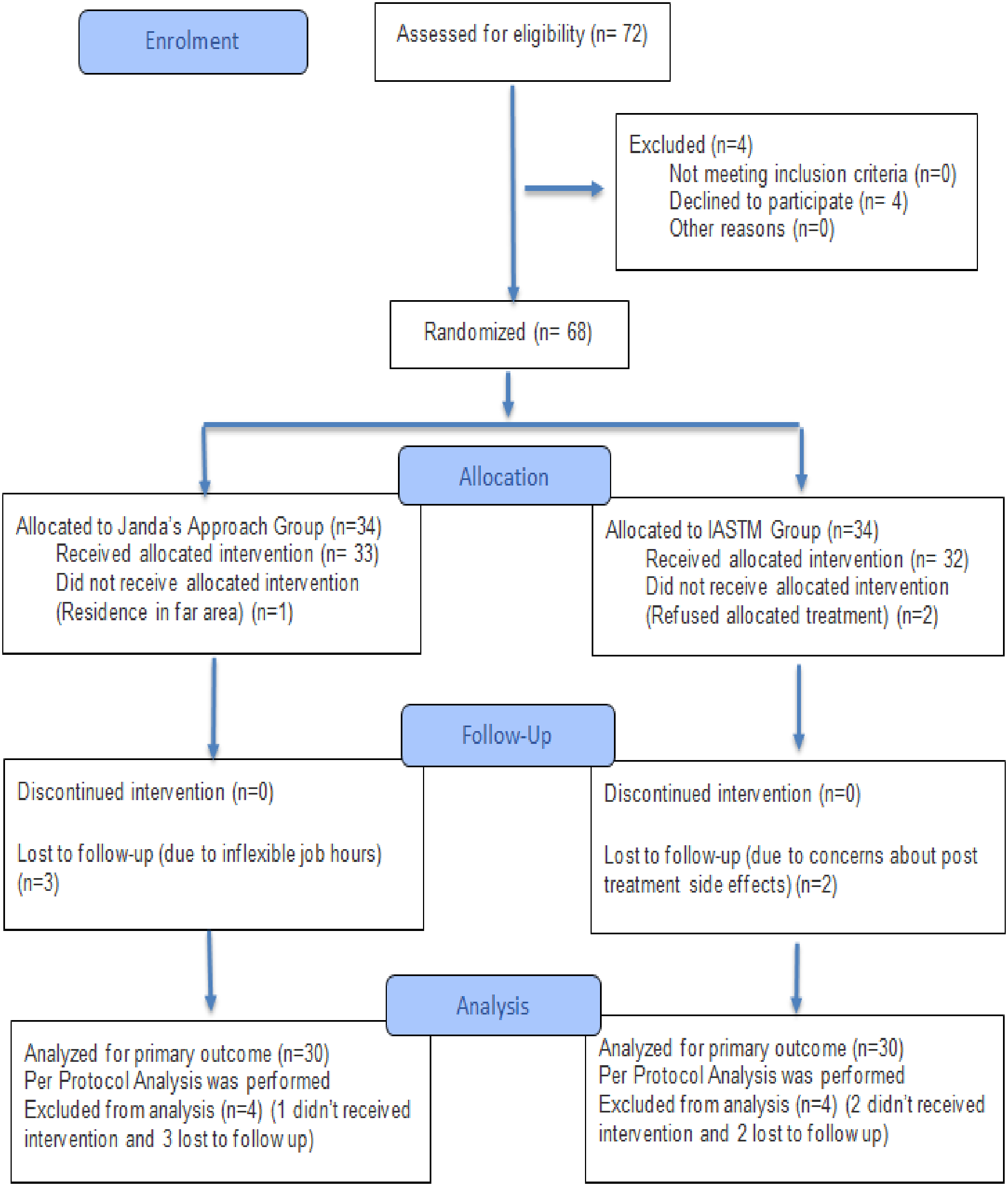
CONSORT Flow Diagram.

**Figure 2.**
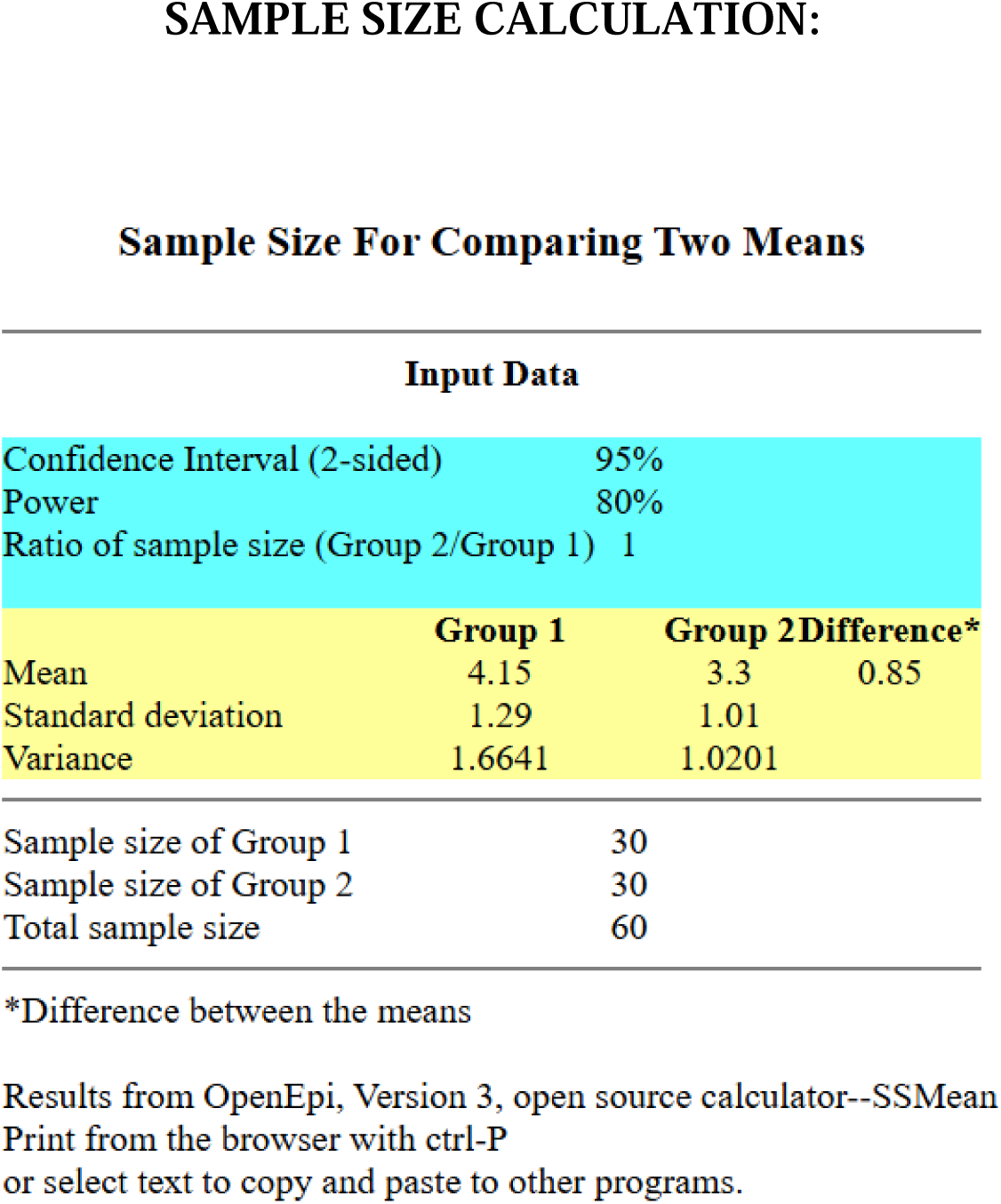
Sample Size Calculation through OpenEpi.

Participant recruitment and follow-up were conducted between August 2025 and February 2026. The trial was completed according to the planned study duration and was not terminated prematurely.

### Intervention Delivery and Concomitant Care

Both interventions were administered three times per week for six weeks. Participants in th**e** Janda’s Approach group received static stretching, isometric strengthening, and sensorimo**tor** training, while participants in the IASTM group received instrument-assisted soft tissu**e** mobilization and isometric strengthening. Both interventions were administered according to the predefined treatment protocols.

Both groups received routine physiotherapy consisting of a hot pack and transcutaneous electrical nerve stimulation (TENS) alongside their respective allocated interventions throughout the 6th-week treatment period.

### Baseline Characteristics

Thirty participants in each group completed the study and were included in the final analysis. Results of this study were presented in tabulated form. Table 1 shows baseline demographics and work-related variables among the study participants. Participants were between 21 to 44 years of age, with mean age 29.48 ± 7.18 years. Weight varied between 40 and 92 kg, with an average of 66.26 ± 12.37 kg, while height ranged from 143.26 to 188.98 cm, with a mean of 167.33 ± 9.45 cm. Participants BMI (kg/m^2^) ranged from 13.50 to 32.90, with a mean of 23.87 ± 4.66. Regarding work-related hours, participants spent an average of 4.93 ± 2.41 hours standing (range: 1–12 hours/day), 8.33 ± 2.78 hours sitting (range: 3–18 hours/day), and 6.72 ± 1.66 hours resting (range: 4–12 hours/day). These findings provide an overview of the participant’s demographic characteristics and daily activity patterns.

**Table 1.** Mean Distribution of Baseline Characteristics of Participants.

| **Variables** | **Minimum** | **Maximum** | **Mean** | **Std. Deviation** |
|---|---|---|---|---|
| **Age** | 21.00 | 44.00 | 29.48 | 7.17 |
| **Weight** | 40.00 | 92.00 | 66.25 | 12.36 |
| **Height** | 143.26 | 188.98 | 167.33 | 9.45 |
| **BMI** | 13.50 | 32.90 | 23.86 | 4.66 |
| **St-hrs.** | 1.00 | 12.00 | 4.93 | 2.41 |
| **Sit-hrs.** | 3.00 | 18.00 | 8.33 | 2.77 |
| **Rest-hrs.** | 4.00 | 12.00 | 6.71 | 1.65 |

### Descriptive Statistics of Outcome Measures

The mean and standard deviation of pain (NPRS), fatigue (FSS), and postural alignment (REEDCO) scores at baseline and 6 weeks in both groups are presented in *supplementary table S5*.

### Pain

#### Mean Difference of Pain within Group

The table 2 shows a progressive reduction in pain scores across all time points in both of groups. In Janda group, mean pain score reduced from 6.76±1.38 at baseline to 4.00±0.94 at 3rd week and 1.66±0.71 at 6th week, indicating a marked and consistent improvement. In the IASTM group, pain also reduced from 6.33±1.29 to 4.90±1.24 and 3.73±1.17, but the improvement was comparatively less. Overall, both groups improved over time, with greater reduction observed in the Janda group.

**Table 2.** Within-Group Comparison of Pain Scores (NPRS) at Baseline, 3rd Week, and 6th Week Using Friedman Test in Janda and IASTM Groups.

| Outcome Measure | Group |  | Mean±SD | Min | Max | Percentiles |  |  | Mean Rank |
|  |  |  |  |  |  | 25<sup>th</sup> | Median | 75<sup>th</sup> |  |
|---|---|---|---|---|---|---|---|---|---|
|  | Janda | Baseline | 6.76±1.38 | 5.00 | 9.00 | 6.00 | 6.00 | 8.00 | 3.00 |
|  |  | 3<sup>rd</sup> Week | 4.00±0.94 | 3.00 | 6.00 | 3.00 | 4.00 | 5.00 | 2.00 |
| NPRS |  | 6<sup>th</sup> Week | 1.66±0.71 | 1.00 | 3.00 | 1.00 | 2.00 | 2.00 | 1.00 |
|  | IASTM | Baseline | 6.33±1.29 | 4.00 | 9.00 | 5.00 | 6.00 | 7.00 | 2.98 |
|  |  | 3<sup>rd</sup> Week | 4.90±1.24 | 3.00 | 7.00 | 4.00 | 5.00 | 6.00 | 1.93 |
|  |  | 6<sup>th</sup> Week | 3.73±1.17 | 1.00 | 6.00 | 3.00 | 4.00 | 4.25 | 1.08 |

#### Mean Difference of pain between group

Table 3 shows scores of pain were comparable at baseline, with no statistically significant difference between Janda and IASTM groups (p=0.27), indicating similar initial pain levels. At the 3rd week, statistically significant difference was observed (p=0.005), with Janda group demonstrating lower scores of pain and better mean rank values compared to the IASTM group. By the 6th week, this difference became more pronounced (p=0.00), with the Janda group showing substantially lower pain scores than the IASTM group. Overall, improvement was shown over time in both groups; however, Janda group exhibited significantly more pain reduction at follow-up assessments.

**Table 3.**
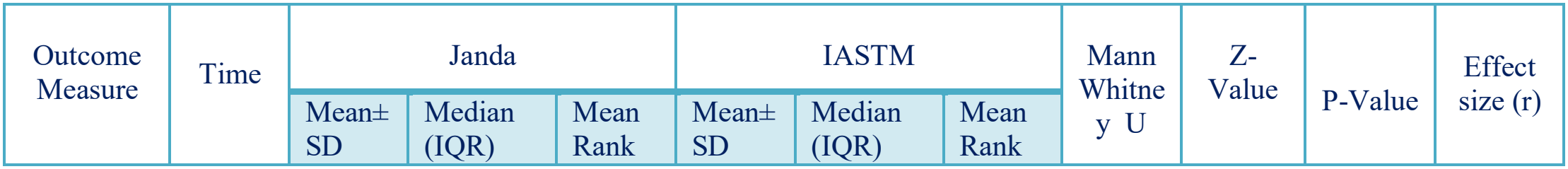
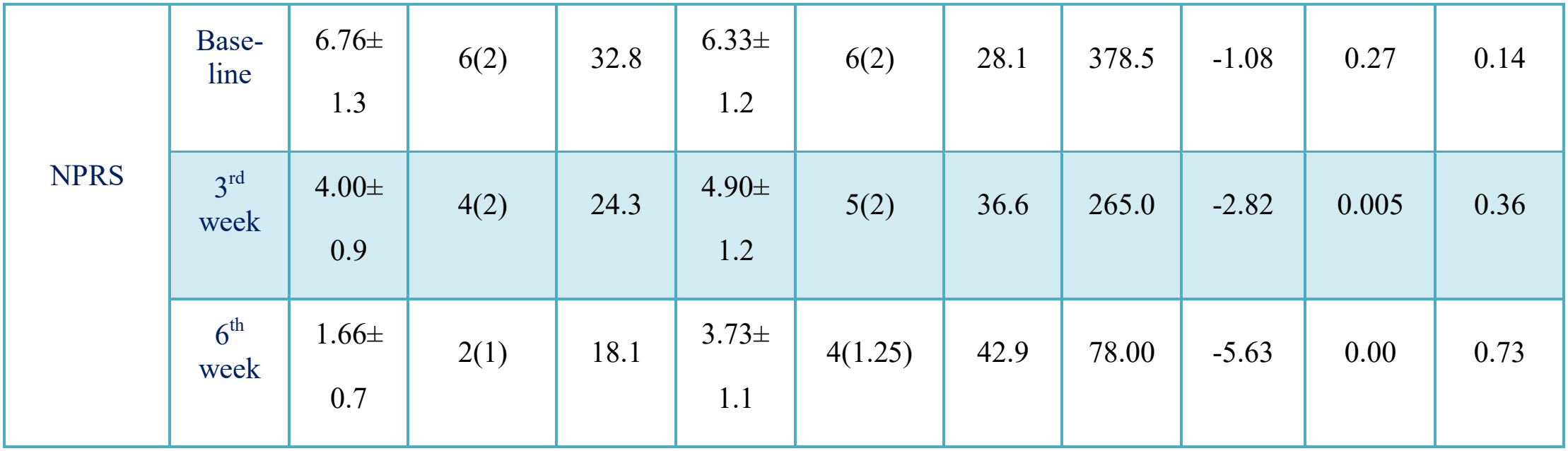
Between-Group Comparison of Pain Scores (NPRS) at Baseline, 3rd Week, and 6th Week Using Mann–Whitney U Test between Janda and IASTM Groups.

| Outcome Measure | Time | Janda |  |  | IASTM |  |  | Mann Whitney U | Z-Value | P-Value | Effect size (r) |
|  |  | Mean±SD | Median (IQR) | Mean Rank | Mean±SD | Median (IQR) | Mean Rank |  |  |  |  |
|---|---|---|---|---|---|---|---|---|---|---|---|
| NPRS | Base-line | 6.76±1.3 | 6(2) | 32.8 | 6.33±1.2 | 6(2) | 28.1 | 378.5 | -1.08 | 0.27 | 0.14 |
|  | 3<sup>rd</sup> week | 4.00±0.9 | 4(2) | 24.3 | 4.90±1.2 | 5(2) | 36.6 | 265.0 | -2.82 | 0.005 | 0.36 |
|  | 6<sup>th</sup> week | 1.66±0.7 | 2(1) | 18.1 | 3.73±1.1 | 4(1.25) | 42.9 | 78.00 | -5.63 | 0.00 | 0.73 |

### Fatigue

#### Mean Difference of fatigue within group

This table 4 shows the within-group repeated measures analysis of FSS scores. There was significant time effect on FSS scores (Pillai’s = 0.954, p = 0.000), with Mauchly’s test indicating a violation of sphericity (W = 0.794, p = 0.001). Time and group interaction was also significant (Pillai’s = 0.722, p = 0.000), indicating that changes in FSS scores over the 6 week period differed between Group I and Group II.

**Table 4.** Repeated measures analysis of FSS to assess changes in fatigue within group over time.

| Variable | Pillai’s Value | P-Value | Mauchly’s W | P-Value | Sum of Square | Mean Square | P-Value |
|---|---|---|---|---|---|---|---|
| FSS | 0.95 | 0.0 | 0.79 | 0.001 | 13981.87 | 6990.93 | 0.0 |
| FSS* Group | 0.72 | 0.0 | - | - | 1805.23 | 902.61 | 0.0 |

#### Mean Difference of fatigue between group

The table 5 shows that levels of fatigue were comparable between two groups at baseline, with no statistically significant difference observed (p=0.328), indicating similar initial fatigue status. At the 3rd week, a significant difference emerged (p=0.000), with Janda group demonstrating greater reduction in FSS scores compared to the IASTM group. This difference became more pronounced by the 6th week (p=0.000), where the Janda group showed substantially lower fatigue levels. Overall, although improvement over time was shown in both groups but Janda group exhibited significantly greater reduction in fatigue compared to IASTM group.

**Table 5.** Between-Group Comparison of Fatigue Severity Scale (FSS) Scores at Baseline, 3rd Week, and 6th Week Using Independent Samples t-Test between Janda and IASTM Groups.

| Outcome Measure | Time Points | Janda<br>Mean±SD | IASTM<br>Mean±SD | t-value | p-value | Effect size (r) |
|---|---|---|---|---|---|---|
| FSS | Baseline | 47.96±5.39 | 49.30±5.05 | -0.987 | 0.328 | 0.13 |
|  | 3rd week | 32.00±5.27 | 42.86±4.57 | -8.525 | 0.000 | 0.75 |
|  | 6th week | 18.70±4.86 | 35.40±4.97 | -13.148 | 0.000 | 0.87 |

### Posture

#### Mean Difference of posture within group

The table 6 indicates a progressive improvement in posture scores across all time points in both groups. In Janda group, mean score of REEDCO increased from 11.8±5.33 at baseline to 24.6±2.91 at the 3rd week and further to 39.1±4.16 at the 6th week, reflecting substantial postural correction over time. This improvement is supported by rising median, percentile, and means rank values. Similarly, the IASTM group demonstrated improvement, with mean scores increasing from 10.0±4.35 at baseline to 20.3±3.69 at the 3rd week, and 27.8±3.63 at the 6th week. Although a positive trend is evident, the magnitude of improvement is comparatively lower than that observed in the Janda group. Overall, improvements in posture were shown in both groups; however, Janda group exhibited greater enhancement over study period.

**Table 6.** Within-Group Comparisons of REEDCO Posture Scores at Baseline, 3rd Week, and 6th Week Using Friedman Test in Janda and IASTM Groups.

| Outcome Measure | Group |  | Mean±SD | Min | Max | Percentiles |  |  | Mean Rank |
|  |  |  |  |  |  | 25<sup>th</sup> | Median | 75<sup>th</sup> |  |
|---|---|---|---|---|---|---|---|---|---|
|  | Janda | Base-line | 11.8±5.33 | 0.00 | 20.00 | 8.75 | 15.0 | 15.0 | 1.00 |
|  |  | 3<sup>rd</sup> Week | 24.6±2.91 | 20.00 | 30.00 | 25.0 | 25.0 | 25.0 | 2.00 |
| REEDCO |  | 6<sup>th</sup> Week | 39.1±4.16 | 30.00 | 45.00 | 35.0 | 40.0 | 40.0 | 3.00 |
|  | IASTM | Base-line | 10.0±4.35 | 5.00 | 15.00 | 5.00 | 10.0 | 15.0 | 1.02 |
|  |  | 3<sup>rd</sup> Week | 20.3±3.69 | 15.00 | 25.00 | 18.7 | 20.0 | 25.0 | 2.03 |
|  |  | 6<sup>th</sup> Week | 27.8±3.63 | 20.00 | 35.00 | 25.0 | 30.0 | 30.0 | 2.95 |

#### Mean Difference of posture between group

Table 7 shows that overtime posture scores improved in both groups, with greater improvements in Janda group. At baseline, there was no significant difference between groups (UZ=Z345.5, ZD=D-1.64, pD=D0.10). By the 3rd week, the Janda group had a mean of 24.6Z±Z2.9 versus 20.3Z±Z3.6 in the IASTM group, showing a significant difference (UZ = Z 186.0, ZZ = Z-4.23, pZ<Z0.001). At the 6th week, the difference widened further, with means of 39.1Z±Z4.1 and 27.8Z±Z3.6 for the Janda and IASTM groups, respectively (UZ = Z23.5, ZZ = Z-6.49, pZ<Z0.001). These findings indicate that the Janda approach led to significantly greater posture improvement over the study period.

**Table 7.** Between-Group Comparison of Posture (REEDCO) at Baseline, 3rd Week, and 6th Week Using Mann–Whitney U Test between Janda and IASTM Groups.

| Outcome Measure | Time | Janda |  |  | IASTM |  |  | Mann Whitney U | Z-Value | P-Value | Effect size (r) |
|  |  | Mean±SD | Median (IQR) | Mean Rank | Mean±SD | Median (IQR) | Mean Rank |  |  |  |  |
|---|---|---|---|---|---|---|---|---|---|---|---|
| REEDCO | Base-line | 11.8±5.3 | 15(6.25) | 33.9 | 10.0±4.3 | 10 (10.0) | 27.0 | 345.5 | -1.64 | 0.10 | 0.21 |
|  | 3<sup>rd</sup> week | 24.6±2.9 | 25(0.00) | 39.3 | 20.3±3.6 | 20(6.25) | 21.7 | 186.0 | -4.23 | 0.00 | 0.55 |
|  | 6<sup>th</sup> week | 39.1±4.1 | 40(5.00) | 44.7 | 27.8 ±3.6 | 30(5.00) | 16.2 | 23.50 | -6.49 | 0.00 | 0.84 |

### Harm

No adverse events were reported in Janda’s group. Mild redness and soreness were reported following IASTM. Two participants in the IASTM group were lost to follow-up due to concerns regarding post-treatment side effects.

## DISCUSSION

This study’s objective was to evaluate effectiveness of Janda’s Approach relative to IASTM in improving pain, fatigue and posture among individuals with Upper Cross Syndrome (UCS). The results demonstrated marked improvement in pain, fatigue and posture in both groups. Conversely; when comparing the two groups, based on statistical analysis there was a meaningful difference in group treated by Janda’s Approach better findings than IASTM having p-value <0.05. Current study reported pre-intervention NPRS value 6.76±1.38 in Janda’s group whereas pre-intervention NPRS value 6.33±1.29 in IASTM group. In contrast, post-intervention NPRS value of Janda’s Approach was 1.6667±0.71116 while post-intervention NPRS value of IASTM was 3.73±1.17 (p-value=0.00). This demonstrated that Janda’s Approach was significant in alleviating pain among patients having UCS. Kim et al.(2019) reported that Janda-based stretching program showed more improvement in pain reduction, ROM and muscular strength in women of middle aged who reported symptoms of musculoskeletal system^4^. Thus, the study findings are consistent with results of current research where Janda group demonstrated better reduction in pain, fatigue and more improvement in posture compared to IASTM group. On other hand, Mahmood et al.(2021) concluded that IASTM in combination with routine PT was found to be more effective in managing cervical pain (5.7±0.65 to 1.57±0.56, p-value=0.000) as compared to routine PT alone in patients with UCS^7^. The authors suggested that the mechanical stimulation provided by IASTM may enhance local circulation, reduce myofascial restrictions, and improve soft tissue extensibility, thereby facilitating pain reduction. Findings of this study partially support current study results, where IASTM also proved beneficial in improving pain and other outcomes. Although IASTM has given short-term improvements, the overall effect was greater in the Janda group. Moreover, a systematic review along with meta-analysis by Abonie et al.(2025) evaluated effectiveness of Pilates on the fatigue among individuals having chronic conditions^22^. However, population is different from UCS but mechanism for reducing fatigue through Pilates which also involves stretching and strengthening components aligns with principles defined by Dr. Vladimir Janda. They concluded that Pilates has therapeutic outcomes on functional mobility and thus enhances quality of life and reduces fatigue in the chronic conditions. Similarly, the current study presented better improvements in fatigue in Janda group rather than IASTM, attributing to the components of Janda’s Approach which specifically targets muscle imbalance. However, literature reporting effects of Janda’s Approach in evaluating fatigue among individuals of UCS was limited leading to a literature gap. Similarly, Bostan et al.(2024) concluded that IASTM along with exercise therapy significantly reduced pain levels and enhanced muscle endurance (p-value=0.028) in contrast to exercise therapy alone (p-value=0.201) in chronic neck pain patients^23^. Yet fatigue was not measured directly in this study but improvement in muscle endurance was measured suggesting benefits for muscular efficiency and fatigue tolerance. These results provide indirect support for IASTM role in reducing fatigue symptoms as limited literature was found evaluating IASTM effects on fatigue directly in UCS, highlighting clear gap in literature. Limited research has investigated the effects of Janda’s Approach and IASTM on fatigue in upper crossed syndrome. Therefore, the present study provides novel evidence by assessing fatigue using the Fatigue Severity Scale. In terms of postural outcomes, evidence from study of Murugaraj et al.(2023) demonstrated that comprehensive corrective exercise program (CCEP) showed significant improvement in posture from 3.88±2.07 to 8.88±2.07 for forward head (p-value=0.0001), 5±2.35 to 9.44±1.57 for thoracic kyphosis (p-value=0.0002) and 5.55±2.83 to 9.44±1.57 for shoulder (p-value=0.0024)^24^. Although intervention used was not Janda but CCEP closely relates to the principles of Janda’s Approach. Results of following study are consistent with current research as Janda group demonstrated significant improvement in postural alignment assessed by REEDCO posture assessment scale. Similarly, Mylonas et al.(2021) reported that application of IASTM enhances soft tissue extensibility and contribute to postural correction^25^. These results are consistent with current study in which although IASTM group showed improvements in pain, fatigue and posture but effects were short term. Despite the fact that many studies demonstrate significant reduction in pain post corrective exercise program based on Principles of Janda’s Approach, some relative findings indicates that no single intervention consistently yields better results than others. Similarly, Naseer et al.(2022) performed a quasi-experimental study in order to compare posture correction and strengthening exercises among individuals with UCS and reported improvements in posture but no difference (statistical) in pain variable between the two groups (p-value>0.05)^26^. This suggests that whereas corrective exercises can result in pain reduction, their dominance over other interventions or treatment techniques may be limited, especially when outcome measures achieve corresponding improvements across other interventions.

Overall, both Janda’s Approach and IASTM significantly improved pain, fatigue, and posture in individuals with upper crossed syndrome. However, Janda’s Approach demonstrated superior clinical outcomes, suggesting that a comprehensive program targeting muscle imbalance and neuromuscular control may be more effective for the management of upper crossed syndrome.

### Limitations

The present study had several limitations. First, the study duration was relatively short, and long-term effects of the interventions were not assessed. In addition, the relatively small sample size may limit the generalizability of the findings. The participants were also recruited from a specific age group, which may restrict the applicability of the results to other age groups. Furthermore, some participants were lost to follow-up, which may have influenced the final outcomes. Daily activities and ergonomic habits of participants were not strictly monitored, which could have affected the observed treatment outcomes. Finally, only selected outcome measures were assessed, while other functional aspects were not included.

### Suggestions

Future research should include larger samples and longer treatment and follow-up periods to assess the long-term effects of the interventions. Studies should also examine different age and occupational groups and include additional outcomes such as quality of life and functional ability. Comparisons with other physiotherapy interventions, along with patient education and ergonomic correction, may provide broader clinical insight and improve treatment outcomes.

## CONCLUSION

Both Janda’s approach and IASTM significantly improved pain, fatigue, and posture in individuals with upper crossed syndrome. However, Janda’s approach demonstrated greater overall improvement and may provide superior clinical benefits through its comprehensive focus on muscular imbalance and postural control.

## DECLARATION

### Ethical statement

Ethical approval for this study was obtained from the Institutional Review Board (IRB) Department of Physical Therapy, FORS Lahore (Approval No. DPT/ERB/36; Approval date: 19/08/2025). Written informed consent was obtained from all participants before enrollment.

### Data Availability Statement

The datasets generated during the current study are not publicly available due to participant confidentiality and ethical requirements but are available from the corresponding author upon reasonable request, subject to ethical approval.

## AI acknowledgment

ChatGPT (OpenAI) was used to assist with CONSORT checklist completion and wording of selected manuscript sections. All AI-assisted content was reviewed and verified by the authors.

## Author contributions

**Sadia Sabir:** Study conception and design, data collection, statistical analysis, data interpretation, manuscript drafting and editing, and overall coordination of the research.

**Malika:** Study conception and design, data collection, data interpretation.

**Kainat:** Study conception and design, data collection, data interpretation.

**Dr. Khizra Hamid:** Supervised the research, provided scientific guidance, Statistical analysis, critical review of thesis and manuscript, and approved the final version.

**All authors** read and approved the final manuscript.

