## supplemental tables S1-S5 for "Effects of Janda’s Approach Versus Instrument Assisted Soft Tissue Mobilization on Pain, Fatigue and Posture among Individuals with Upper Cross Syndrome: Randomised Clinical Trial"

Table S1: FITT of Routine PT

| Parameters | Hot Pack | TENS |
| --- | --- | --- |
| Frequency | 3 days/week for 6 weeks | 3 days/week for 6 weeks (50 Hz) |
| Intensity | Patient dependent | Strong (pulse width 150µs) |
| Type | Electrical | High TENS |
| Time | 15mins | 15mins |

Table S2: FITT of Janda's Approach

| Parameters | Janda’s Approach |
| --- | --- |
| Frequency | 3 days/week for 6 weeks |
| Intensity | 15-second holds for stretching  3 maximal voluntary contractions held for 3 seconds for strengthening |
| Type | Stretching (5 mins), Strengthening (5 mins), Sensorimotor training (10 mins) – 20mins |
| Time | 30mins/ session |
| Cool Down | 10 mins (controlled arm swings and neck nodding) |

Table S3: FITT of IASTM

| Parameters | IASTM |
| --- | --- |
| Frequency | 3 days/week for 6 weeks |
| Intensity | Patient dependent |
| Type | Graston Tool (10mins), Isometric strengthening (10mins) |
| Time | 30mins/ session |
| Cool Down | 10 mins (Ice pack) |

Table S4: Normality Testing of Variables

| SHAPIRO WILK TEST | | | | |
| --- | --- | --- | --- | --- |
| Variables | | Statistics | Significance | Mean ± SD |
| Pre NPRS | Group I | 0.87 | 0.002 | 6.76±1.38 |
|  | Group II | 0.93 | 0.083 | 6.33±1.29 |
| Pre FSS | Group I | 0.94 | 0.130 | 47.9±5.39 |
|  | Group II | 0.96 | 0.469 | 49.3±5.05 |
| Pre REEDCO | Group I | 0.83 | 0.000 | 11.8±5.33 |
|  | Group II | 0.77 | 0.000 | 10.0±4.35 |

Table S5: Comparison of outcome variables pre- and post-intervention showing mean ± SD

| Group | | Pre NPRS | NPRS 6wks | Pre FSS | FSS 6wks | Pre REEDCO | REEDCO 6wks |
| --- | --- | --- | --- | --- | --- | --- | --- |
| Janda  (Group I) | Mean | 6.76 | 1.66 | 47.9 | 18.7 | 11.8 | 39.1 |
|  | SD | 1.38 | 0.71 | 5.39 | 4.86 | 5.33 | 4.16 |
| IASTM (Group II) | Mean | 6.33 | 3.73 | 49.3 | 35.4 | 10.0 | 27.8 |
|  | SD | 1.29 | 1.17 | 5.05 | 4.97 | 4.35 | 3.63 |
| Total | Mean | 6.55 | 2.70 | 48.6 | 27.0 | 10.9 | 33.5 |
|  | SD | 1.34 | 1.41 | 5.23 | 9.73 | 4.91 | 6.90 |
